# MAP3D, a patient-centered, quantitative, generalizable outcome measure for describing outcomes with primary aldosteronism therapies

**DOI:** 10.64898/2026.12.17.26370674

**Authors:** S Marie, M Grundy, C Yeo, JL Pasieka, S Przybojewski, C Caughlin, C Wright, E Venos, AA Leung, GA Kline

## Abstract

**Background:** Consensus-based metrics for outcomes in primary aldosteronism(PA) therapy are categorical, target-based, and non-comparable between treatments. We developed a metric that is quantitative, continuous, generalizable between treatments, patient-oriented, and focused upon magnitude of improvement with PA therapy.

**Methods:** The metric, “MAP3D,” represents the product of the sum of daily anti-hypertensive medication doses by mean arterial pressure achieved. We applied the metric to PA patients undergoing adrenal vein sampling and targeted therapy between 2022-2024. Outcomes by treatment modality were grouped by PASO/PAMO, and then by MAP3D and %change in MAP3D.

**Results:** From 153 evaluable cases, 45% had adrenalectomy, 55% medical therapy with median outcome ascertainment at 214 and 398 days respectively. PASO/PAMO-Complete clinical response occurred in 50% of surgical cases and 39% of medical cases, but there was no difference in the %decrease in MAP3D between surgical-Complete vs surgical-Partial clinical response (-74%[-60 to -79] vs -70%[-54 to -79], p=0.29) or medical-Complete vs medical-Partial clinical response (- 21%[0 to -57%] vs -27%[+36 to -50], p=0.81). No difference in %MAP3D change was seen in the surgical PASO-Complete vs Partial biochemical response (-72%[-50 to -78] vs -68%[-56 to -78], p=0.62) nor between any of PAMO medical-Complete, Partial, or Absent biochemical responses(p=0.98).

**Conclusions:** Consensus-based, categorical, target-oriented PA therapy measures fail to capture magnitude of change in blood pressure and daily medication requirements in patients and under-estimate the value of PA-targeted interventions. The MAP3D metric integrates magnitude of change along a continuous scale in targeted PA therapy and is more suitable for comparing or reporting various interventions.

## Introduction

Primary aldosteronism (PA) is the leading cause of secondary hypertension^1^ and carries higher risk for cardiovascular and renal complications, as well as premature mortality^2^, compared to essential hypertension^3–5^. PA responds well to disease-targeted treatment^6^. Surgical adrenalectomy is generally preferred for appropriately selected patients with lateralizing disease, whereas mineralocorticoid receptor antagonist therapy is the mainstay of treatment for non-lateralizing disease and patients who are not candidates for surgery. However, outcome assessment remains challenging because PA encompasses heterogeneous clinical presentations^7^ (beyond the classic dichotomy of unilateral or bilateral disease), including varied etiopathogenesis^8^, histopathologies^9^, and somatic driver mutations^10^, along with varying degrees of concomitant primary hypertension.^11^

Standardised outcome assessment frameworks, such as the Primary Aldosteronism Surgical Outcome (PASO)^12^ and Primary Aldosteronism Medical Outcome (PAMO)^13^ criteria, provide a systematic approach to evaluating treatment response, facilitating the assessment of treatment efficacy and, in selected contexts, informing prognosis^11,14,15^. Nevertheless, limitations in the ability of existing frameworks to quantify the magnitude of clinical benefit to the individual remain^16^. These frameworks classify clinical outcomes into rigid response categories (i.e., “complete,” “partial,” and “absent”) that do not consider finer, continuous gradients of response according to the degree of blood pressure reduction and/or the incremental reduction in antihypertensive medication burden achieved following treatment^17^. Consequently, patients with similar magnitude of improvement in blood pressure control or medication requirements may be classified to different response categories using PASO or PAMO^18^. Furthermore, although biochemical measures such as potassium normalisation and changes in renin provide important information regarding treatment response, they do not necessarily reflect the full extent of the clinical benefit experienced by individual patients^19^. A complementary, quantitative, and clinically interpretable continuous metric of treatment benefit may therefore improve the description of outcomes in PA.

In this study, we propose MAP3D, a quantitative metric designed to make clinically meaningful treatment outcomes readily interpretable. This metric is calculated with simple values; mean arterial pressure and total defined daily dose of all anti-hypertensive drugs. It is intended to quantify the magnitude of benefit achieved following surgical or medical treatment, complementing existing categorical outcome frameworks. By providing a metric measure of clinical improvement, it may help distinguish between patients who experience different degrees of benefit despite being classified within the same response category. Such a metric could support comparisons between management strategies, irrespective of the treatment modality used. When interpreted alongside established biochemical and clinical assessments, this metric may provide additional information to support a more individualised understanding of treatment benefit.

## Methods

As an analysis of the Calgary AVS Database Project, this study was approved by the institutional Conjoint Health Research Ethics Board, project REB18-0199.^20^ A waiver of consent was granted for access to personal identifiable health information consistent with the conditions under section 50, Health Information Act of Alberta. Due to privacy laws, individual patient data from the dataset are not available for public sharing.

### MAP3D as a patient-centred outcome metric

In view of the limitations to PAMO and PASO-based outcome criteria, we sought to develop a novel quantitative metric to describe patient-important outcomes following targeted PA therapy. We prioritized outcomes with immediate patient relevance, easily reproducible across populations, and structured from readily accessible, routinely collected clinical data. The metric was developed to be broadly applicable irrespective of treatment modality received (e.g., surgery, medical therapy, ablation, etc.) to facilitate comparisons, and calculable at multiple different time points across any given follow up window. It was important for the metric to not hinge upon any specific “target” as these may be different across countries and can vary over time (e.g., guidelines for target blood pressure levels). Lastly, we designed the metric to be a continuous, rather than categorical variable, to reflect the continuum of possible treatment benefits and to allow for communication of treatment outcomes to patients in both relative and absolute terms.

Accordingly, we identified that the blood pressure achieved and the intensity of anti-hypertensive therapy to be the most important patient-relevant outcomes that are routinely measured following treatment. For standardization, we used mean arterial pressure (MAP) and the total defined daily dose of anti-hypertensive medications (DDD), including mineralocorticoid receptor antagonists (MRA), if used. The DDD was calculated using the World Health Organization definition whereby the DDD was based on the average dose per day using the Anatomic Therapeutic Classification code for each medication^20^. The DDD provides a standardized unit of measurement, commonly used by population health researchers to describe trends in drug consumption and specifically to permit comparisons between population groups^21,22^. We calculated each of these components as follows:

* MAP = [SBP + (2*DBP)]/3, in mmHg.

* DDD = amount of drug prescribed (mg) /assigned DDD value of the drug (mg)

The proposed integration of these components was designated MAP3D and calculated as follows:

MAP3D = MAP*(ΣDDD +1) where ΣDDD represents the sum of all the anti-hypertensive DDD. Within the parentheses, the integer “1” was included to provide a lower boundary; this integer ensured that the MAP3D metric was not inflated for patients with very little medication or no medications at all following targeted treatment (such that, for the latter scenario, MAP3D simply equals MAP, rather than 0).

### Calgary AVS Database

The Calgary AVS Database is a long-established (2005 onwards), comprehensive dataset of patients with PA who underwent adrenal vein sampling (AVS) at the Foothills Medical Centre. This database has been previously employed for numerous published studies and in international collaborations^23–27^. For the present study, the Calgary AVS database was chosen as the primary data source given that it provides reasonable assurance that all included patients had a recognized diagnosis of PA. The approach to diagnosis of PA in

Calgary has been largely constant over the past two decades, as previously described in prospective studies^28,29^. Briefly, our approach aligns well with the 2025 Endocrine Society PA guidelines^30^ wherein PA was diagnosed in patients with hypertension who had concomitantly low renin and non-suppressed plasma aldosterone concentrations. Patients were screened for PA with a plasma aldosterone concentration and direct renin concentration measuring using immunoassay. Generally, an aldosterone-to-renin ratio of > 60 pmol/mIU was considered to be compatible with PA and the final interpretation was based on the discretion of the ordering physician and guided by the patient context and physician expertise.

In the province of Alberta, government-administered health care data is comprehensive and captured in a single, province-wide electronic health record (Epic Systems) containing clinic visit notes, diagnostic imaging, and laboratory test results from 2021. These records are linked to the Calgary AVS Database by a unique patient identifier number. The majority of patients referred for AVS performed at our centre were under the care of a physician in the Endocrine Hypertension Clinic.

### Study Cohort Construction

For the present study, we assembled a cohort from the Calgary AVS database of patients who had an AVS performed between Jan. 1, 2022, and Dec 31, 2024. The selected timeframe was intended to capture patients for whom at least up to 12 months of follow up care would be possible, dated from the time of AVS, with complete records available through the electronic record system. Additionally, for patients who were treated medically, we recorded whether they were treated using a renin-titration approach (i.e., to target an unsuppressed renin)^30^ (although there was no defined prospective treatment protocol per se and many patients were treated prior to publication of the ES2025 guidelines). Included subjects were those who had a documented initial specialty clinic visit for PA and formal discharge note from that same clinic. Charts were excluded if the patients were a) lost to follow up, b) deceased, or c) contained insufficient data to calculate MAP3D.

### MAP3D Outcome Description

Patients were categorized according to treatment received: medical therapy (irrespective of AVS results) or surgery. For each group, MAP3D and other standard disease parameters (potassium, creatinine, renin, SBP and DBP) were tabulated at baseline and at final clinic visit, along with the change in each parameter with treatment. The ΔMAP3D and % change in MAP3D was reported for each population to estimate the typical treatment effects measured by MAP3D, seen across a population undergoing either type of PA therapy (surgical or medical).

### MAP3D and PASO or PAMO Outcome Descriptions

Each subject in the respective group (surgical or medical) was assigned an outcome using the PASO (surgery) or PAMO (medical) consensus criteria: Complete, Partial, or Absent response for both Clinical and Biochemical measures. For each group, MAP3D, ΔMAP3D and % change in MAP3D were analyzed and compared to the PASO and PAMO’s Complete, Partial, and Absent outcome categories.

### Exploratory Subgroup Analyses

We performed a stratified analysis comparing MAP3D related outcomes between medically and surgically treated patients.

### Statistical Methods

Population demographics, clinical variables and primary outcome measures are presented as descriptive statistics. Normally distributed continuous variables are presented as means and standard deviations (SD); non-parametric distributions are described using medians with interquartile ranges (IQR). Paired within-group comparisons were performed by two-tailed student t test if normally distributed, or Wilcoxon signed rank test if not. Between-group (unpaired) comparisons were performed with the two-tailed student t test if normally distributed, or Mann-Whitney test if not. Tests for differences in comparison of 3 groups were performed with a Kruskal-Wallis test for non-parametrically distributed groups with subsequent within-group Dunn’s test for post-hoc multiple paired comparisons with p-values adjusted for multiple comparisons. One-way ANOVA was used for 3-way comparisons for normally distributed variables with Tukey corrections for post-hoc between-group comparisons. All statistics were performed using GraphPad 6.0 (La Jolla, CA, USA) and p<0.05 taken to indicate statistical significance.

## Results

The cohort assembly is shown in Figure 1; between 2022 and 2024 there were 206 unique AVS procedures performed in PA patients. Of these, 53 (26%) were excluded, mostly because there was loss to follow up prior to final outcome determination or incomplete data for the MAP3D calculation. From the remaining 153 evaluable cases, there were 85 cases (55.5%) who received MRA medical therapy and 68 (44.5%) who underwent unilateral adrenalectomy. In the medical therapy cohort, the median (IQR) time between AVS and on-therapy repeat renin measure was 326 (109-605) days, and the median (IQR) time between AVS and final outcome ascertainment was 398 (197-722) days. In the adrenalectomy group, the median (IQR) time between surgery and post-op renin re-measurement was 83(37-214) days and the median (IQR) time between surgery and final outcome ascertainment was 214 (112-354) days. The complete PASO and PAMO outcome grouping of all cases is demonstrated in Supplemental Figure 1.

**Figure 1:**
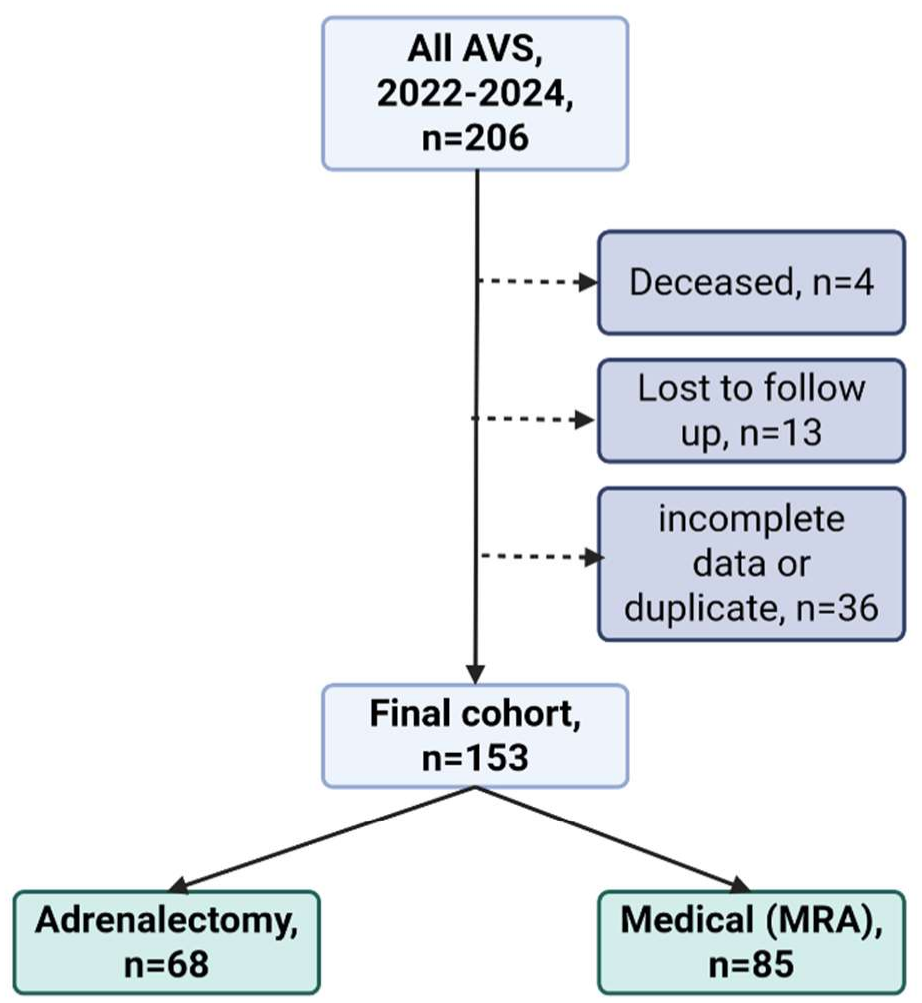
Study cohort assembly. AVS, adrenal vein sampling, MRA, mineralocorticoid receptor antagonist.

### Surgically treated PA

The baseline characteristics and all outcome measures are shown in Table 1 for the cohort of patients who underwent surgical treatment. Many in the surgical cohort presented with a severe PA phenotype with hypokalemia and hypertension with a mean (SD) DDD of 3.4 (2.1); nearly half (47%) were treated with an MRA at baseline. Renin was suppressed (median [IQR] of 2.2 mIU/L [1.1-3.9]) with high aldosterone (median [IQR] of 630 pmol/L [444-924]); the mean ARR was more than 400% above the suggested threshold definition of PA. Figure 2 demonstrates the multiple individual component outcomes of the surgical group. As expected, there were clinically and statistically significant decreases in SBP, DBP, the ARR, and estimated glomerular filtration rate (eGFR) after treatment, as would be expected following surgery for PA^31,32^. Significant increases in serum potassium and renin were observed in most cases along with marked reduction in DDD. Analysis of the primary metric of interest, the MAP3D, showed a mean (SD) decrease of -313 (191), corresponding to a median 71 (56-78)% decrease over baseline (p<0.0001).

**Figure 2:**
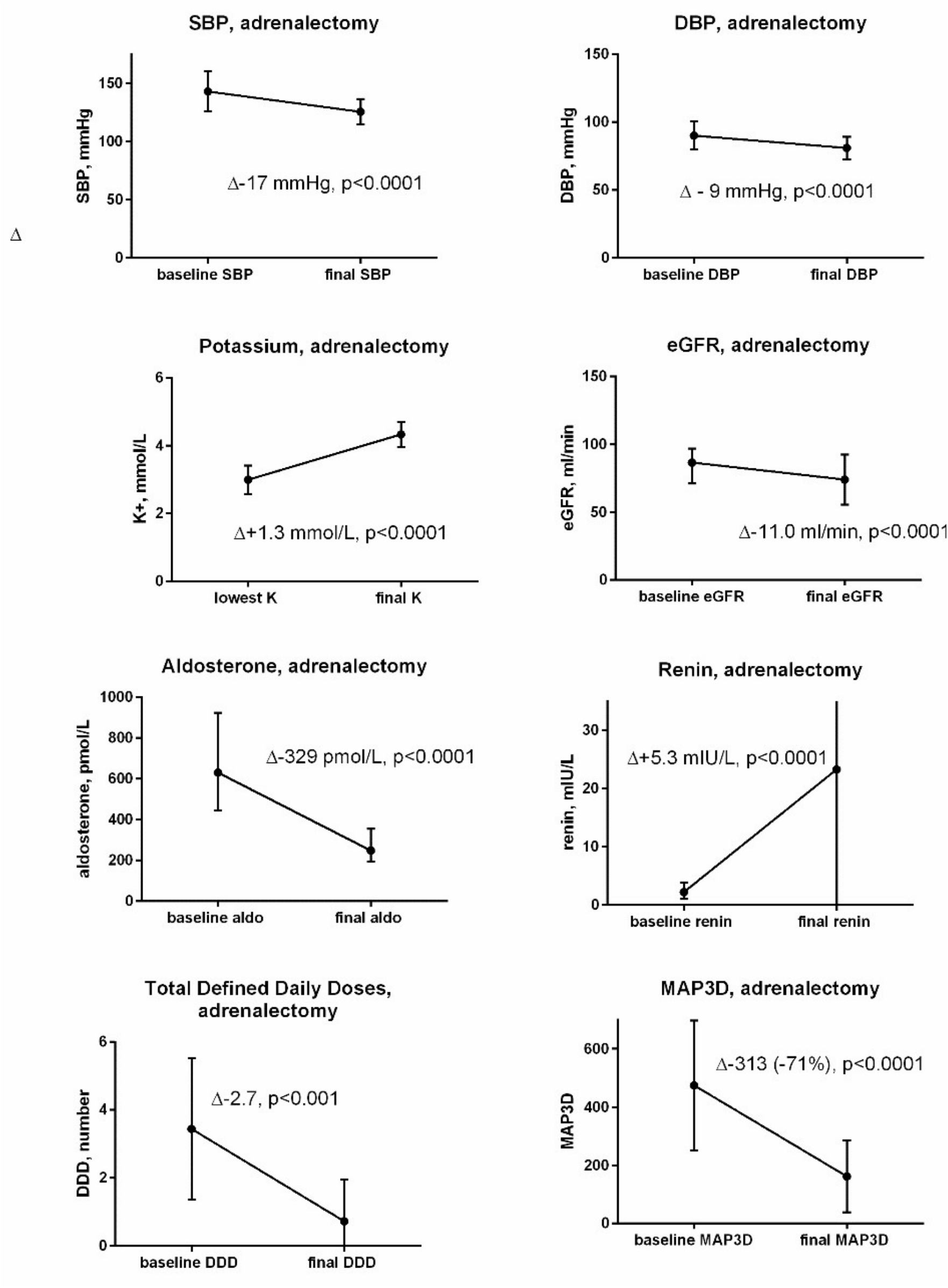
Individual components and MAP3D change pre vs post adrenalectomy. SBP, systolic blood pressure, DBP, diastolic blood pressure, eGFR, estimated glomerular filtration rate.

**Table 1:** Population baseline demographics.

| **Parameter** | **Medical Rx (n=85)** | **Surgical therapy (n=68)** |
|---|---|---|
| Age, y, | 57 (11) | 57 (11) |
| Male, % | 32 (38%) | 27 (54.4%) |
| Lowest K, mmol/L, | 3.3 (0.4) | 3.0 (0.4) |
| Baseline eGFR, ml/min, | 86 (16) | 87 (71-97) |
| Aldosterone, pmol/L, | 452 (334-636) | 630 (444-924) |
| Renin, mIU/L, | 3.1 (1.4-4.4) | 2.2 (1.1-3.9) |
| ARR, pmol/mIU, | 155 (98-292) | 272 (124-555) |
| Baseline SBP, mmHg, | 138 (126 – 146) | 142 (130-153) |
| Baseline DBP, mmHg, | 86 (80-93) | 91 (84-97) |
| Baseline MAP, mmHg, | 104 (96-110) | 109 (100-115) |
| Baseline total DDD, | 2.3 (1.3 – 4.5) | 3.1 (2.0-4.7) |
| Baseline MAP3D, | 361 (242 – 544) | 451 (314-607) |
| CCB usage, % | 55 (65%) | 48 (71%) |
| BB usage, % | 25 (29%) | 13 (19%) |
| ACEi/ARB, % | 42 (49%) | 36 (53%) |
| Diuretic, % | 22 (26%) | 9 (13%) |
| MRA or ENaCi, % | 26 (31%) | 32 (47%) |
| Other, % | 15 (18%) | 11 (16%) |
| Days between AVS and treated ARR measure (medical) or between surgery and post-op ARR measure | 326 (109-605) | 83 (37-214) |
| Days between AVS and final clinic visit (medical) or between surgery and final visit | 398 (197-722) | 214 (112-354) |

SBP, systolic blood pressure, DBP, diastolic blood pressure, eGFR, estimated glomerular filtration rate, ARR, aldosterone-renin-ratio, CCB calcium channel blocker, BB, beta-blocker, ACEi – angiotensin converting enzyme inhibitor, ARB, angiotensin receptor blocker, MRA, mineralocorticoid receptor antagonist, ENaCi, epithelial sodium channel inhibitor, AVS, adrenal vein sampling.

### Medically treated PA

Baseline characteristics of those who were treated medically are shown in Table 1. For most of the baseline variables, the medically treated cohort had slightly lower disease severity than the surgical cohort, but many still had a history of hypokalemia, multi-drug resistant hypertension, and suppressed renin; the median ARR was still more than 2-times higher than the recommended threshold for diagnosis of PA. At baseline evaluation, the median (IQR) DDD was 2.3 (1.3-4.5), despite 31% of patients having an MRA listed as one of their baseline anti-hypertensive medications. Over the course of follow up, 63 (75%) had a repeat measure of renin and aldosterone after MRA initiation. In Figure 3, the outcome variables for the entire medically treated cohort are shown; each of the outcome measures had a similar direction and magnitude of change, as was seen in the surgical group with the exception of aldosterone levels which rose as expected following initiation of MRA therapy. At final outcome ascertainment, the median DDD (which included MRA dose in the calculation) showed a trend toward reduction by -0.33 but did not reach statistical significance. The mean (SD) spironolactone dose was 63 (37) mg and median (IQR) DDD for any MRA or ENaC inhibitor was 0.67 (0.33-1.33). Medically treated patients in whom post-targeted treatment renin was measured had a final median (IQR) DDD for any MRA or ENaC inhibitor of 1.0 (0.67-1.33). Despite significant decrease in blood pressure and advantageous biochemical changes, the primary study measure of interest, MAP3D, was unchanged compared to baseline suggesting that overall, the blood pressure lowering benefits of MRA therapy were not associated with a large decrease in total daily medication use for most patients.

**Figure 3:**
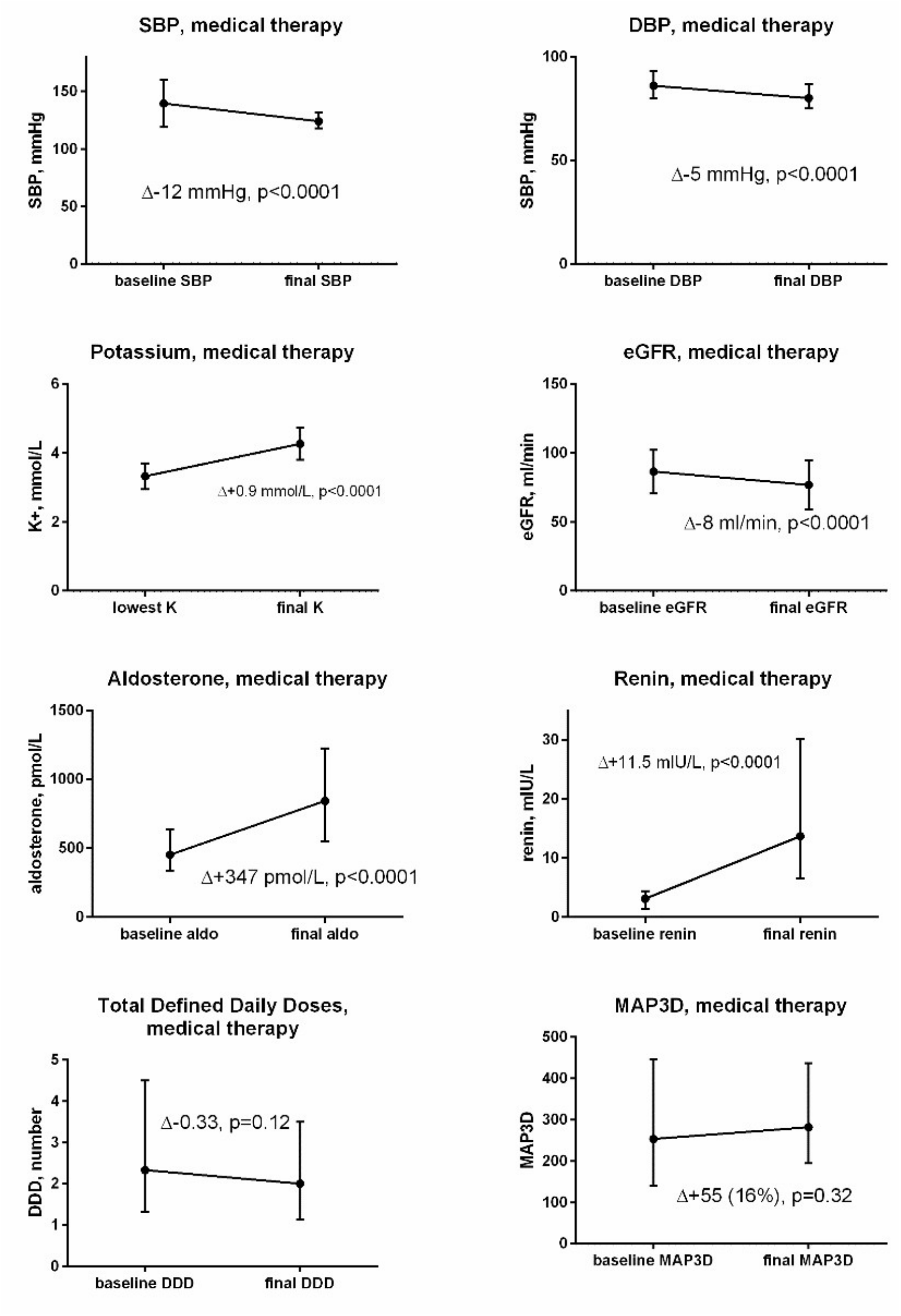
Individual components and MAP3D change pre vs post MRA therapy. SBP, systolic blood pressure, DBP, diastolic blood pressure, eGFR, estimated glomerular filtration rate.

### MAP3D compared to PASO outcomes for patients undergoing adrenalectomy

PASO-Clinical: Within the surgical cohort, 33 (49%) patients achieved a Clinical-Complete response, 33 (49%) achieved a Clinical-Partial response and just 2 (2%) had a Clinical-Absent response (subsequent data details suppressed due to n<5). Figure 4 shows the change in each individual outcome measure seen with each sub-cohort by PASO-Clinical categorization and Table 2 shows the comparison of individual measures between the PASO-Clinical response groups. The direction of change was clinically and statistically significant and in the direction expected in all measures within both the Complete and Partial Groups. Although the final SBP (121 vs 129 mmHg, p<0.01) and DDD (0 vs 1.0, p<0.01) was better in the Complete vs Partial Groups (by PASO design, which required normalization of SBP and DBP for Complete response), the PASO-Partial group had a greater overall drop in MAP3D (p=0.002) than in the PASO-Complete group and neither group was different from the other by post-op renin, aldosterone, or % change in MAP3D from baseline (-74% [PASO Complete] vs -70% [PASO-Partial] p=0.29 NS). PASO-Biochemical: Within the surgical cohort, 38 (58%) patients achieved a Biochemical-Complete response, 24 (37%) achieved a Biochemical-Partial response and just 3 (5%) had a Biochemical-Absent response (subsequent data details suppressed due to n<5).

**Figure 4:**
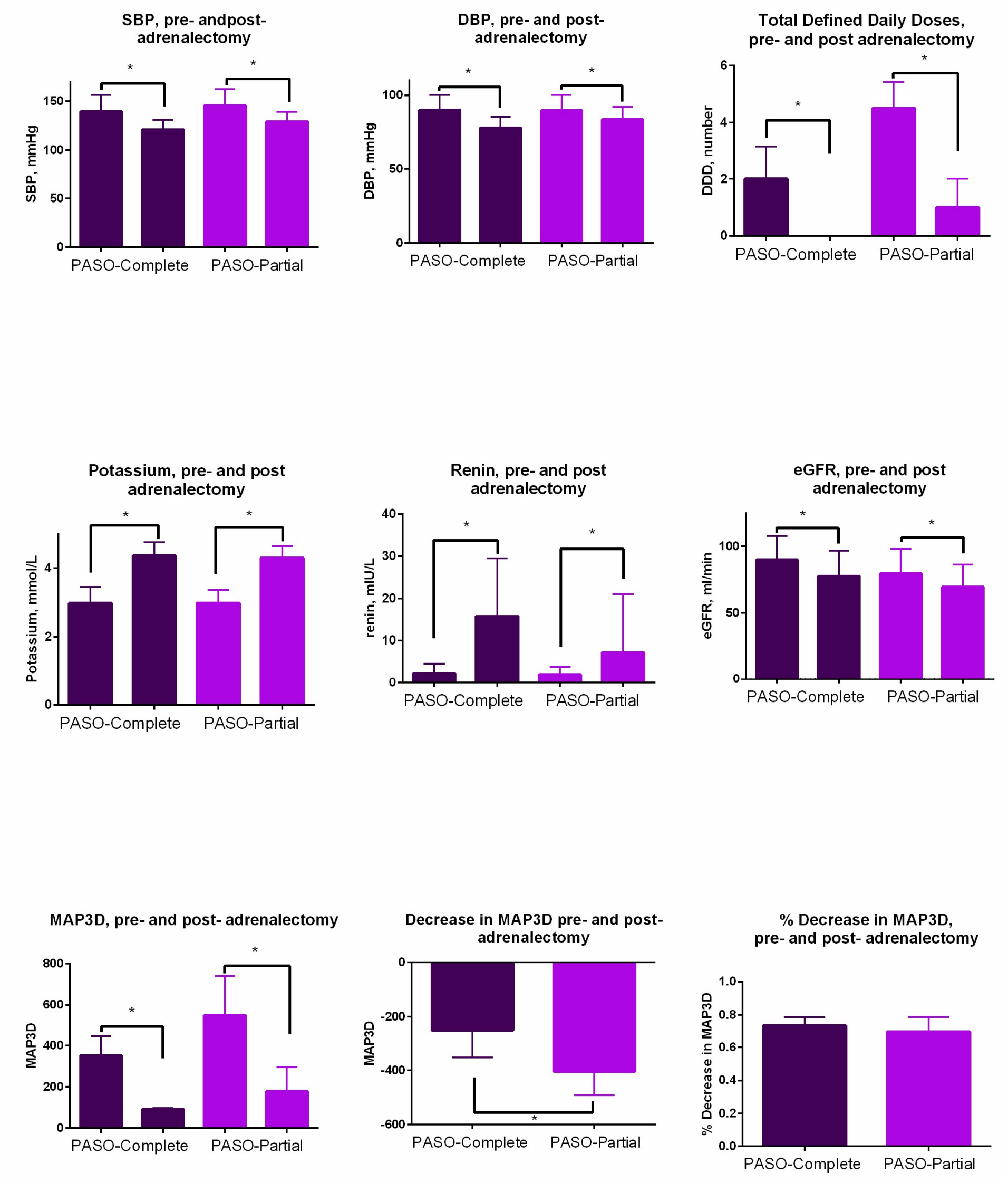
Individual component outcomes and MAP3D change in adrenalectomy patients, grouped by PASO Clinical Response categories. SBP, systolic blood pressure, DBP, diastolic blood pressure, eGRF, estimated glomerular filtration rate.

**Table 2:** Adrenalectomy outcomes by PASO Clinical response classification.

| **Outcome (adrenalectomy)** | **Complete Clinical response, n=33** | **Partial Clinical response, n=33** | **p-value** |
|---|---|---|---|
| Age, y | 55 (12) | 59 (10) | 0.1 |
| SBP, mmHg | **121 (114-131)** | **130 (122-1137)** | **0.003** |
| DBP, mmHg | **78 (72-85)** | **82 (79-91)** | **0.006** |
| MAP, mmHg | **92 (84-98)** | **98 (93-104)** | **0.001** |
| K+, mmol/L | 4.3 (4.1-4.7) | 4.4 (4.2-4.5) | NS |
| eGFR, ml/min | 78 (19) | 69 (17) | 0.07 |
| Renin, mIU/L | 16 (5-30) | 7.2 (3.5-21) | 0.16 |
| Aldosterone, pmol/L | 228 (158-320) | 259 (195-363) | 0.24 |
| ΣDDD | **0 (by definition)** | **1.0 (0.33-2.0)** | **<0.0001** |
| Final MAP3D | **92 (84-98)** | **179 (111-295)** | **<0.0001** |
| Delta MAP3D | **-252 (-132 to -351)** | **-404 (-278 to -492)** | **0.002** |
| % decrease in MAP3D vs baseline | -74% (-60 to -79%) | -70% (-54 to – 79%) | 0.29 |

\*normally distributed variables presented as means (SD) and non-parametrically distributed variables as median (IQR). SBP, systolic blood pressure, DBP, diastolic blood pressure, MAP, mean arterial pressure, eGFR, estimated glomerular filtration rate, DDD, defined daily dose.

Supplemental Table 1 shows the individual and composite outcome measures from the surgical group, according to PASO Biochemical response. There was a difference in renin and ARR (by PASO design, which required normalization of the ARR for Complete response), but there were no significant differences in any other parameter, or in MAP3D or % change in MAP3D; by all outcome measures reported, similar benefits were seen irrespective of PASO groupings.

### MAP3D compared to PAMO outcomes under MRA therapy

PAMO-Clinical: Within the medical (MRA) cohort, 33 (39%) patients achieved a Clinical-Complete response, 44 (52%) patients achieved a Clinical-Partial response, and 8 (9%) patients had a Clinical-Absent response. Figure 5 demonstrates the change in each individual outcome measure seen with each sub-cohort by PAMO-Clinical categorization and Table 3 shows the comparison of all individual outcome measures between the PAMO-Clinical response groups. There was no difference in the median spironolactone dose used in any of the 3 groups, nor in the median DDD for MRA or ENaC inhibitor (p=0.53). The direction and magnitude of change for all outcome measures was clinically and statistically significant; these were in the expected direction for both the Complete and Partial response groups. In the Absent response group, potassium and renin were significantly higher after treatment, even though they were categorized as “Absent response” by PAMO. Although the final SBP (120 vs 126 mmHg, p<0.05) and MAP3D were slightly lower in the Complete response group (by PAMO design, which required normalization of SBP and DBP), the PAMO-Partial group had a greater final median DDD (2.7 vs 1.3, p<0.05) and showed a similar range of MAP3D vs baseline compared to the Complete response group. There was no difference between Complete or Partial responders in terms of % decrease in MAP3D with therapy, suggesting that aside from more medications required in the Partial responders (both at baseline and at final outcome determination), the outcomes and magnitude of changes after MRA therapy were no different between the groups.

**Figure 5:**
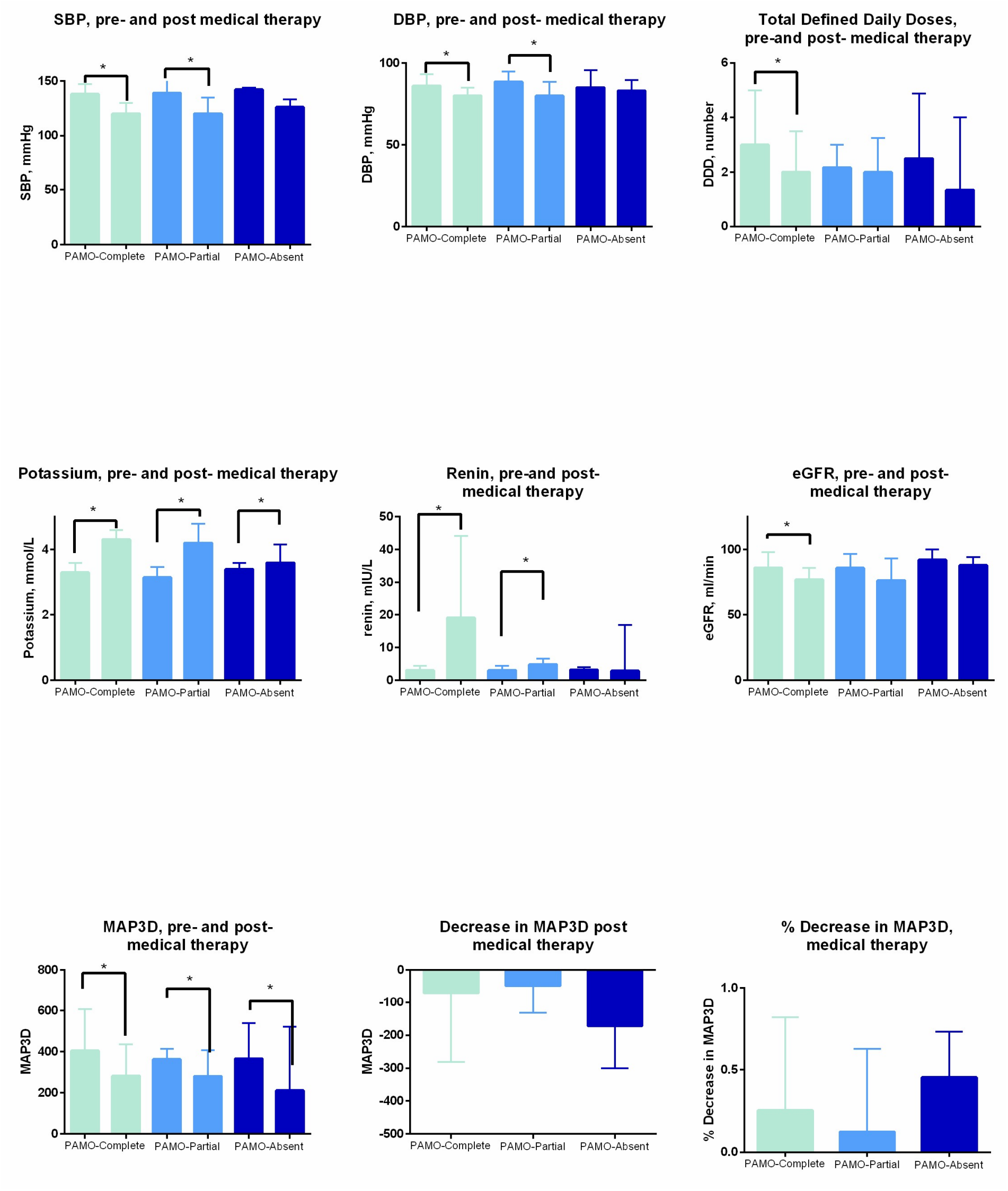
Individual component outcomes and MAP3D change in medically treated (MRA) patients, grouped by PAMO Clinical Response categories. SBP, systolic blood pressure, DBP, diastolic blood pressure, eGRF, estimated glomerular filtration rate.

**Table 3:** Medical (MRA) therapy outcomes by PAMO Clinical response classification.

| **Outcome<br>(all med, IQR)** | **Complete Clinical,<br>N=33** | **Partial Clinical,<br>n=44** | **Absent Clinical,<br>N=8** | **p-value<br>(ANOVA)** |
|---|---|---|---|---|
| Age, y | 51 (47-64) | 51 (41-59) | 48 (29-54) | 0.041 |
| SBP, mmHg | **120 (117-125)\*<sup>ϕ</sup>** | **126 (120-136)\*** | **136 (123-152)<sup>ϕ</sup>** | **0.003** |
| DBP, mmHg | 80 (75-83) | 83 (75-90) | 87 (79-97) | 0.04 |
| MAP, mmHg | **93 (89-97)\*** | **97 (90-102)\*** | **103 (92-114)** | **0.01** |
| K, mmol/L | 4.1 (4-4.4) | 4.3 (40-4.8) | 4.1 (3.9-4.3) | 0.12 |
| eGFR, ml/min | 81 (66-98) | 76 (61-91) | 69 (53-84) | 0.18 |
| Renin, mIU/L | 14 (10-30) | 14 (5.9-30) | 13 (8.7-63) | 0.97 |
| ΣDDD | **1.3 (0.7-2)\*<sup>ϕ</sup>** | **2.7 (1.3-4.0)\*** | **2.9 (1.4-4.8)<sup>ϕ</sup>** | 0.0005 |
| Median SP dose, mg | 50 (50-100) | 50 (50-75) | 50 (25-50) | 0.41 |
| Median MRA DDD | 1.0 (0.7-2.0) | 1.0 (0.7-1.9) | 0.7 (0.33-1.7) | 0.53 |
| Final MAP3D | **207 (159-288) \*<sup>ϕ</sup>** | **370 (145)\*** | **420 (210)<sup>ϕ</sup>** | **0.0001** |
| Delta MAP3D | **-51 (-1 to -181)\*** | **-115 (264)<sup>ϕ</sup>** | **+90 (144)\* <sup>ϕ</sup>** | **0.03** |
| % change in MAP3D | **-21% (0-57%)\*** | -27% (+36 to -50%) | **+34% (46%)\*** | **0.03** |

\*paired comparison < 0.05, **<sup>ϕ</sup>** paired comparison < 0.05, SBP, systolic blood pressure, DBP, diastolic blood pressure, MAP, mean arterial pressure, eGFR, estimated glomerular filtration rate, ΣDDD, sum of all defined daily doses, SP, spironolactone, MRA, mineralocorticoid receptor antagonist.

PAMO-Biochemical: In the medical (MRA) cohort where post-therapy biochemical monitoring was completed (n=63), there were 43 (68%) patients who achieved a PAMO-Complete response, 12 (19%) patients with a PAMO-Partial response and 8 (13%) patients with a PAMO-Absent response. Supplemental Table 2 demonstrates all the final outcome parameters in the three groups. By PAMO design, the Absent response group had lower potassium and renin levels than the Complete or Partial response groups (p=0.01) but there was no difference between any of the PAMO groups in terms of age, final blood pressure achieved, eGFR, total DDD, total or % change in MAP3D, and no statistically significant difference in the median DDD for MRA or ENAC inhibitors used (all p=NS).

### Exploratory Analyses

To illustrate how MAP3D can be used to compare outcome responses for different treatment types, the MAP3D and individual outcome data for medically vs surgically treated patients are presented in Supplemental Table 3. All individual outcome parameters were similar in both groups, but the surgical group achieved a markedly greater decrease in MAP3D compared to medical therapy, with a mean difference of greater than -50% in the adrenalectomy group. The final blood pressure achieved was similar in both groups, but the lower MAP3D in the surgery group was explained by the large reduction in medication use, compared to those who were treated medically.

## Discussion

Prospective, randomized, placebo-controlled trials with patient-relevant health outcomes represent the ideal means of assessing the effectiveness of any intervention or comparing therapies. However, such studies are often not realistically feasible due to the scope and expense involved. As such, surrogate measures continue to be used for monitoring therapeutic interventions and can help estimate the impact of an intervention for an individual patient^33,34^. There are few hard-outcome based randomized trials in the field of PA, and most studies have relied on the close relationship between blood pressure lowering and corresponding reductions in morbidity and mortality,^35,36^ as well as expected benefits associated with lowering aldosterone^4,37–39^.

Addressing the need for a standardized approach for assessing treatment response, the PASO^12^ and PAMO^13^ criteria were developed by international expert consensus, with resulting categories of treatment success. These have proved to be a useful improvement over the prior paradigm where no universal standard for reporting existed^40,41^, and there is some evidence in the literature that PASO classifications generally remain stable over time^42^. However, concern has been raised that PASO and PAMO classifications may not describe outcomes of relevance to patients, as the discrete categories of complete, partial, or absent success do not necessarily capture the nuances of what matters most to patients^43,44^. As also described by Steichen’s review of PAMO^16^, our own experience (Supplemental Figure 1) has been that of a high frequency of classification disagreement between the 6 categories of possible responses. Therefore, in this study, we developed and assessed the performance of a new, patient-centered, and generalizable outcome metric that describes PA treatment response along a quantitative continuum, specifically incorporating surrogate markers that are most relevant to the patient experience: blood pressure achieved and number of anti-hypertensive tablets required per day^45,46^.

In our analysis, we found that there was a mean blood pressure reduction of 12/5 mmHg with targeted medical therapy, along with normalization of potassium and rise in renin in most patients. However, there was little change in the overall intensity of medication use (i.e., an important patient-identified outcome) with minimal difference in MAP3D. These suggest that, from the patient perspective, treatment gains were modest, even though there may have been “complete” response for many (according to PAMO criteria). The apparent gains from medical therapy may be inadvertently exaggerated by PAMO criteria, as MRA therapy is conspicuously not counted when calculating the total daily defined dose of antihypertensive drugs (even though all patients are on MRA therapy); but from the patient perspective, the daily use of an MRA is clinically significant and not inconsequential, even though it is not accounted for by the PAMO criteria. “Partial responders” to medical therapy had considerably higher drug usage (DDD) than “Complete responders” despite the same potassium, renin and MRA dosing, raising the possibility that there was another factor present which limited the ability to reduce other medications. Excessive dietary salt intake could be a common explanation^47,48^ but was not routinely measured.

For those who underwent surgery, the mean blood pressure reduction of 17/9 mmHg was associated with large decreases in daily medication requirements and MAP3D, which may help explain the previous observations that surgical PA treatments (where possible) appear to have superior clinical outcomes in terms of cardiovascular disease and mortality^49,50^. In both the medical and surgical groups, the number of “Absent” responders was very low; this is in keeping with previous studies showing that hypertensive patients with low renin/high aldosterone are nearly uniformly responsive to aldosterone-targeted therapy^28^.

One of the cardinal strengths of MAP3D is that it can be used to assess both medical and surgical responses. Eventually, this metric may prove useful for counseling patients as to the expected changes from various PA-targeted therapies and may be useful for future studies that seek to describe or compare outcomes in different populations or those evaluating novel therapies. We envision MAP3D calculations as being an adjunct to PASO or PAMO categorization; the MAP3D metric does not account for biochemical changes of therapy which are believed to be important to outcome and perhaps prognostication^38,51^.

Biochemical thresholds play an important role in the diagnosis of PA^52,53^ and will likely continue to be relevant in measuring outcomes^54^ although more recent studies have advocated for a continuum-based view of both blood pressure and biochemistry in PA^55^. It may be that inclusion of MAP3D in PA treatment outcome determination may provide additional information to better understand the magnitude of change and patient-level response, in addition to categorical judgements. A specific study of MAP3D change associated with specific patient-reported outcome measures would help to confirm the relevance to the patient experience of PA therapy.

“Incremental magnitude of change” is an important concept in CV risk management, frequently employed as a primary outcome or as a metric in meta-regression analysis^56^. Clinicians regularly speak of the magnitude of benefit seen with a 5 mmHg blood pressure reduction^57^, or 0.5% change in HbA1c^58^, or 1 mmol/L lowering of LDL cholesterol^59^. Not all patients can achieve the stringent idealized CV risk factor targets advocated by guidelines^60^ and therefore it is important to pursue the benefit there is to be had from any amount of risk factor reduction, even if imperfect. Both PASO and PAMO use attainment of blood pressure targets in their categorical definitions of response; magnitude of change is considered, but only whether a patient response is greater or less than a fixed threshold change of 20/10 mmHg. MAP3D measures have the advantage of demonstrating net change actually achieved, whether or not it surpasses a 20/10 mmHg margin or achieves a target threshold. This should encourage patients and physicians as it has been shown that even a 10 mmHg drop in BP should be associated with a meaningful reduction in CV injury events, stroke, and heart failure^61^.

There are several caveats to interpretation of this data. The MAP3D formula was devised based upon extensive clinical experience with PA patients; formal patient engagement should investigate the patient view of a MAP3D (and PASO/PAMO) approach. Demonstrated use in other centers and with other patient populations would be useful for determining the reproducibility or heterogeneity of the score in larger cohorts. Linkage studies to large databases or prospective studies could help determine the extent, if any, to which MAP3D metrics are associated with cardio-renal outcomes of interest. In terms of a single centre study, the observed surgical and medical outcomes, and especially their comparison, should be interpreted with caution. Surgical outcomes (MAP3D or PASO) could be a function of surgical patient selection; medical outcomes (MAP3D or PAMO) could be affected by multiple factors including medication adherence, physician experience, or concomitant hypertension causes. Additionally, our retrospective data from 2022-2024 includes patients treated in a variety of locations by physicians of different specialization.

The existence of post-MRA renin measures in our data does not guarantee that they were used for the purpose of MRA titration, as our study period predated the Endocrine Society’s 2025 guidelines for PA. Prospective, sequential, renin-titration guided MRA use may well prove to be more effective at achieving a decrease in MAP3D by reducing other medication burden, as intended by the 2025 guidelines^30^.

## Conclusions

Caveats notwithstanding, the observed discordance between MAP3D and PASO and PAMO classifications raises certain concerns about the latter criteria. In both PASO- and PAMO-rated cases, our analysis demonstrated that the magnitude of intervention effect for both surgery and medical therapy did not show any association with the Complete or Partial categorizations. Those deemed to be “Complete responders” had no better net effect in blood pressure with medication burden than those deemed to be “Partial responders.” Patients achieving biochemical complete success (medical or surgical) had higher renin and higher potassium, but no difference in drug burden, blood pressure or decrease in MAP3D. This suggests that biochemical “achievements” in PA therapy may not be associated with practically perceived differences for patients. Therefore, a practice of MRA titration to biochemical outcomes after achieving blood pressure control or medication reduction should be investigated in a prospective, blinded clinical trial to determine if there is benefit in future outcomes. These observations also raise the question as to interpretability of PASO or PAMO as stand-alone metrics of therapy; in particular, the term “Partial response” may lead to the false impression that somehow, the patient has done more poorly in response to therapy than might have been hoped or have been achieved by a “Complete responder.” Although not necessarily intended for individual patient use, it should be investigated whether labels such as “Partial” or “Absent” response adversely affect the patient perception and treatment satisfaction.

In summary, we have developed and demonstrated the use of a novel, quantitative outcome metric that is relevant to PA-targeted therapies. With wider validation it may prove to be a useful adjunct to PASO or PAMO scoring of outcomes, potentially permitting effect comparisons between medical, surgical, and ablative therapies in the future.

## Data Availability

Due to privacy laws, individual patient data from the dataset are not available for public sharing.

## References

1. Huang M, Li J, Zhao X, Fu R, Li X, Jiang W. Global and regional prevalence and cardiovascular risk of primary aldosteronism: a systematic review and meta-analysis. Current Problems in Cardiology. 2024;49(10):102791.

2. Gkaniatsa E, Zverkova Sandström T, Rosengren A, Trimpou P, Olsson DS, Lind M, Muth A, Johannsson G, Ragnarsson O. Mortality in Patients With Primary Aldosteronism: A Swedish Nationwide Study. Hypertension. 2023;80(12):2601–2610.

3. Lassen MCH, Ostrominski JW, Claggett BL, Wijkman MO, Lee J, Van’t Hof JR, Shah AM, Biering-Sørensen T, Solomon SD, Brown JM, Vaduganathan M. Spectrum of Primary Aldosteronism and Risk of Cardiovascular Outcomes: The Atherosclerosis Risk in Communities Study. JAMA Cardiology. 2026;11(4):341–351.

4. Monticone S, D’Ascenzo F, Moretti C, Williams TA, Veglio F, Gaita F, Mulatero P. Cardiovascular events and target organ damage in primary aldosteronism compared with essential hypertension: a systematic review and meta-analysis. The Lancet Diabetes and Endocrinology. 2018;6(1):41–50.

5. Mulatero P, Monticone S, Bertello C, Viola A, Tizzani D, Iannaccone A, Crudo V, Burrello J, Milan A, Rabbia F, Veglio F. Long-term cardio- and cerebrovascular events in patients with primary aldosteronism. The Journal of clinical endocrinology and metabolism. 2013;98(12):4826–33.

6. Yang Y, Reincke M, Williams TA. Prevalence, diagnosis and outcomes of treatment for primary aldosteronism. Best Practice and Research: Clinical Endocrinology and Metabolism. 2020;34(2):101365.

7. Born-Frontsberg E, Reincke M, Rump LC, Hahner S, Diederich S, Lorenz R, Allolio B, Seufert J, Schirpenbach C, Beuschlein F, Bidlingmaier M, Endres S, Quinkler M. Cardiovascular and cerebrovascular comorbidities of hypokalemic and normokalemic primary aldosteronism: Results of the German conn’s registry. Journal of Clinical Endocrinology and Metabolism. 2009;94(4):1125–1130.

8. St-Jean M, Bourdeau I, Martin M, Lacroix A. Aldosterone is aberrantly regulated by various stimuli in a high proportion of patients with primary aldosteronism. Journal of Clinical Endocrinology and Metabolism. 2021;106(1):E45–E60.

9. Wu V-C, Peng K-Y, Kuo Y-P, Liu H, Tan BC-M, Lin Y-H, Lai T-S, Chen Y-M, Chueh JS, TAIPAI. Subtypes of Histopathologically Classical Aldosterone-Producing Adenomas Yield Various Transcriptomic Signaling and Outcomes. Hypertension. 2021;78(6):1791–1800.

10. Turcu AF, Tezuka Y, Lim JS, Salman Z, Sehgal K, Liu H, Larose S, Parksook WW, Williams TA, Cohen DL, Wachtel H, Zhang J, Dorwal P, Satoh F, Yang J, et al. Multifocal, Asymmetric Bilateral Primary Aldosteronism Cannot be Excluded by Strong Adrenal Vein Sampling Lateralization: An International Retrospective Cohort Study. Hypertension. 2024;81(3):604–613.

11. Tetti M, Brüdgam D, Burrello J, Udager AM, Riester A, Knösel T, Beuschlein F, Rainey WE, Reincke M, Williams TA. Unilateral Primary Aldosteronism: Long-Term Disease Recurrence After Adrenalectomy. Hypertension. 2024;81(4):936–945.

12. Williams TA, Lenders JWM, Mulatero P, Burrello J, Rottenkolber M, Adolf C, Satoh F, Amar L, Quinkler M, Deinum J, Beuschlein F, Kitamoto KK, Pham U, Morimoto R, Umakoshi H, et al. Outcomes after adrenalectomy for unilateral primary aldosteronism: an international consensus on outcome measures and analysis of remission rates in an international cohort. The Lancet Diabetes and Endocrinology. 2017;5(9):689–699.

13. Yang J, Burrello J, Goi J, Reincke M, Adolf C, Asbach E, Brűdgam D, Li Q, Song Y, Hu J, Yang S, Satoh F, Ono Y, Libianto R, Stowasser M, et al. Outcomes after medical treatment for primary aldosteronism: an international consensus and analysis of treatment response in an international cohort. The lancet. Diabetes & endocrinology. 2025;13(2):119–133.

14. Yang J, Goi J, Burrello J, Reincke M, Adolf C, Brüdgam D, Li Q, Song Y, Hu J, Yang S, Satoh F, Ono Y, Libianto R, Stowasser M, Li N, et al. Primary Aldosteronism Medical Treatment Outcomes (PAMO) Beyond 12 Months. Hypertension. 2026;83(9):e27431.

15. Burrello J, Burrello A, Stowasser M, Nishikawa T, Quinkler M, Prejbisz A, Lenders JWM, Satoh F, Mulatero P, Reincke M, Williams TA. The Primary Aldosteronism Surgical Outcome Score for the Prediction of Clinical Outcomes after Adrenalectomy for Unilateral Primary Aldosteronism. Annals of Surgery. 2020;272(6):1125–1132.

16. Steichen O. Rating the response of primary aldosteronism to targeted medical treatment with the PAMO criteria. The Lancet. Diabetes & Endocrinology. 2025;13(2):80–81.

17. Goi J, Paja Fano M, Rizo Gellida A, González-Boillos M, Rojas-Marcos PM, Caja Guayerbas L, García Cano AM, Ruiz-Sanchez JG, Gómez-Hoyos E, Recasens M, Barahona San Millan R, Picón César MJ, Díaz Guardiola P, Perdomo CM, Manjón-Miguélez L, et al. Predictors of treatment response to mineralocorticoid receptor antagonists in primary aldosteronism: insights from the SPAIN-ALDO registry. Journal of Hypertension. 2026;44(9):1530–1538.

18. Sellgren F, Koman A, Nordenström E, Hellman P, Hennings J, Muth A. Outcomes After Surgery for Unilateral Dominant Primary Aldosteronism in Sweden. World Journal of Surgery. 2020;44(2):561–569.

19. Suurd DPD, Visscher WP, Vorselaars WMCM, van Beek D-J, Spiering W, Borel Rinkes IHM, Valk GD, Vriens MR, International CONNsortium Study Group. A simplified primary aldosteronism surgical outcome score is a useful prediction model when target organ damage is unknown - Retrospective cohort study. Annals of Medicine and Surgery. 2021;65:102333.

20. WHO Collaborating Centre for Drug Statistics Methodology. ATC/DDD Index 2026.

21. Hutchinson JM, Patrick DM, Marra F, Ng H, Bowie WR, Heule L, Muscat M, Monnet DL. Measurement of Antibiotic Consumption: A Practical Guide to the Use of the Anatomical Therapeutic Chemical Classification and Defined Daily Dose System Methodology in Canada. Canadian Journal of Infectious Diseases and Medical Microbiology. 2004;15(1):389092.

22. Wertheimer AI. The defined daily dose system (DDD) for drug utilization review. Hospital pharmacy. 1986;21(3):233–4, 239–41, 258.

23. So CB, Leung AA, Chin A, Kline GA. Adrenal venous sampling in primary aldosteronism: lessons from over 600 single-operator procedures. Clinical Radiology. 2022;77(2):e170–e179.

24. Leung AA, Burkart JJ, Low JC, Hu L, Mellor K, Austin K, Przybowjewski SJ, Caughlin CE, Wright C, Chin A, Orton DJ, Venos E, Harvey A, Yeo C, Hundemer GL, et al. Big Data Approach to Assessment of an Aldosterone-Renin Ratio for Detection of Potential Surgical Cases of Primary Aldosteronism. Hypertension. 2026;83(5):e26435.

25. Rossi GP, Rossitto G, Amar L, Azizi M, Riester A, Reincke M, Degenhart C, Widimsky J, Naruse M, Deinum J, Schultze Kool L, Kocjan T, Negro A, Rossi E, Kline G, et al. Clinical Outcomes of 1625 Patients with Primary Aldosteronism Subtyped with Adrenal Vein Sampling. Hypertension. 2019;74(4):800–808.

26. Sam D, Kline GA, So B, Hundemer GL, Pasieka JL, Harvey A, Chin A, Przybojewski SJ, Caughlin CE, Leung AA. External Validation of Clinical Prediction Models in Unilateral Primary Aldosteronism. American Journal of Hypertension. 2022;35(4):365–373.

27. Sam D, Kline GA, So B, Pasieka JL, Harvey A, Chin A, Przybojewski SJ, Leung AA. Surgical Outcomes Among Primary Aldosteronism Patients Without Visible Adrenal Lesions. The Journal of clinical endocrinology and metabolism. 2021;106(2):e824–e835.

28. Leung AA, Padwal RS, Hundemer GL, Venos E, Campbell DJT, Holmes DT, Orton DJ, So CB, Przybojewski SJ, Caughlin CE, Pasieka JL, Rabi DM, Kline GA. Confirmatory Testing for Primary Aldosteronism: A Study of Diagnostic Test Accuracy. Annals of Internal Medicine. 2025;178(7):948–56.

29. Leung AA, Padwal RS, Hundemer GL, Venos E, Campbell DJT, Holmes DT, Orton DJ, So CB, Przybowjewski SJ, Caughlin CE, Paskieka JL, Rabi D KGA. Seated Saline Suppression Test for Lateralizing Primary Aldosteronism. Hypertension. 2026;83(5):e26008.

30. Adler GK, Stowasser M, Correa RR, Khan N, Kline G, McGowan MJ, Mulatero P, Murad MH, Touyz RM, Vaidya A, Williams TA, Yang J, Young WF, Zennaro M-C, Brito JP. Primary Aldosteronism: An Endocrine Society Clinical Practice Guideline. The Journal of Clinical Endocrinology & Metabolism. 2025;110(9):2453–2495.

31. Cohen DL, Wachtel H, Vaidya A, Hundemer GL, Tezuka Y, Davio A, Turcu AF, Cohen JB. Primary Aldosteronism in Chronic Kidney Disease: Blood Pressure Control and Kidney and Cardiovascular Outcomes After Surgical Versus Medical Management. Hypertension. 2023;80(10):2187–2195.

32. Wu V, Chan C, Chueh JS, Chen Y, Lin Y, Chang C, Lin P, Chung S, TAIPAI group. Markers of Kidney Tubular Function Deteriorate While Those of Kidney Tubule Health Improve in Primary Aldosteronism After Targeted Treatments. Journal of the American Heart Association. 2023;12(4):e028146.

33. Christensen R, Ciani O, Manyara AM, Taylor RS. Surrogate endpoints: a key concept in clinical epidemiology. Journal of Clinical Epidemiology. 2024;167:111242.

34. Weintraub WS, Lüscher TF, Pocock S. The perils of surrogate endpoints. European Heart Journal. 2015;36(33):2212–2218.

35. Julius S, Kjeldsen SE, Weber M. Outcomes in hypertensive patients at high cardiovascular risk treated with regimens based on vaalsartan or amlodipine: the VALUE randomized trial. Lancet. 2004;363:2022–2031 ST-Outcomes in hypertensive patients.

36. Carey RM, Moran AE, Whelton PK. Treatment of Hypertension: A Review. JAMA. 2022;328(18):1849–1861.

37. K R, KJ S, UM S, F B, HH P. -Beneficial effects of adding spironolactone to recommended antihypertensive. Diabetes Care. 2005;28(9):2106–2112.

38. Hundemer GL, Curhan GC, Yozamp N, Wang M, Vaidya A. Cardiometabolic outcomes and mortality in medically treated primary aldosteronism: a retrospective cohort study. The Lancet Diabetes and Endocrinology. 2018;6(1):51–59.

39. Schneider H, Williams TA, Heinrich DA, Lechner B, Reincke M. Primary aldosteronism long-term outcome: Medical versus surgical therapy. Current Opinion in Endocrine and Metabolic Research. 2019;8(August):132–138.

40. Benham JLJL, Eldoma M, Khokhar B, Roberts DJDJ, Rabi DMDM, Kline GAGA. Proportion of Patients With Hypertension Resolution Following Adrenalectomy for Primary Aldosteronism: A Systematic Review and Meta-Analysis. Journal of Clinical Hypertension. 2016;18(12):1205–1212.

41. Miller BS, Turcu AF, Nanba AT, Hughes DT, Cohen MS, Gauger PG, Auchus RJ. Refining the Definitions of Biochemical and Clinical Cure for Primary Aldosteronism Using the Primary Aldosteronism Surgical Outcome (PASO) Classification System. World Journal of Surgery. 2018;42(2):453–463.

42. Abdelsalam A, Eddama MMR, Rozalen-Garcia V, Chung T-T, Srirangalingam U, Conway GS, Hurel S, Khoo B, Baldeweg SE, Kurzawinski TR, Abdel-Aziz TE. External validation of the PASO prediction score for primary aldosteronism. Endocrine Connections. 2026;15(7):e260255.

43. Vorselaars WMCM, van Beek DJ, Postma EL, Spiering W, Borel Rinkes IHM, Valk GD, Vriens MR, Zarnegar R, Drake FT, Duh QY, Talutis SD, McAneny DB, McManus C, Lee JA, Grant SB, et al. Clinical outcomes after surgery for primary aldosteronism: Evaluation of the PASO-investigators’ consensus criteria within a worldwide cohort of patients. Surgery. 2019;166(1):61–68.

44. Chan YHB, Loh LM, Foo RS, Loh WJ, Lim DST, Zhang M, Sultana R, Tan YK, Ng KS, Tay D, Swee DS, Au V, Tay TL, Khoo J, Zhu L, et al. Re-evaluating absent clinical success after adrenalectomy in unilateral primary aldosteronism. Surgery. 2021;170(5):1389–1396.

45. Mohammed MA, Moles RJ, Chen TF. Medication-related burden and patients’ lived experience with medicine: a systematic review and metasynthesis of qualitative studies. BMJ Open. 2016;6(2).

46. Chen K, Chiou C-F, Plauschinat CA, Frech F, Harper A, Dubois R. Patient satisfaction with antihypertensive therapy. Journal of Human Hypertension. 2005;19(10):793–799.

47. Ragnarsson O, Carlberg B, Olsson T. Dietary salt restriction in primary aldosteronism. J Intern Med. 2023;294:2–3.

48. Bu X, Sun F, Li Q, Zhang H, Jiang N, Luo Y, Zhao Z, Yan Z, He H, Zhu Z. High salt intake exacerbates aldosterone-related target organ damage in patients with primary aldosteronism. Hypertension Research 2025 48:9. 2025;48(9):2339–2348.

49. Samnani S, Cenzer I, Kline GA, Lee SJ, Hundemer GL, McClurg C, Pasieka JL, Boscardin WJ, Ronksley PE, Leung AA. Time to Benefit of Surgery vs. Targeted Medical Therapy for Patients with Primary Aldosteronism: A Meta-analysis. The Journal of Clinical Endocrinology & Metabolism. 2023;(September):1–10.

50. Wu VC, Wang SM, Huang KH, Tsai YC, Chan CK, Yang SY, Lin LY, Chang CC, Lu CC, Lin YH, Chen YM, Chueh JS. Long-term mortality and cardiovascular events in patients with unilateral primary aldosteronism after targeted treatments. European Journal of Endocrinology. 2022;186(2):195– 205.

51. Hundemer GL, Curhan GC, Yozamp N, Wang M, Vaidya A. Renal Outcomes in Medically and Surgically Treated Primary Aldosteronism. Hypertension. 2018;72(3):658–666.

52. Hundemer GL, Baudrand R, Brown JM, Curhan G, Williams GH, Vaidya A. Renin Phenotypes Characterize Vascular Disease, Autonomous Aldosteronism, and Mineralocorticoid Receptor Activity. The Journal of Clinical Endocrinology & Metabolism. 2017;102(6):1835–1843.

53. Hung A, Ahmed S, Gupta A, Davis A, Kline GA, Leung AA, Ruzicka M, Hiremath S, Hundemer GL. Performance of the Aldosterone to Renin Ratio as a Screening Test for Primary Aldosteronism. Journal of Clinical Endocrinology and Metabolism. 2021;106(8):2423–2435.

54. Hundemer GL, Leung AA, Kline GA, Brown JM, Turcu AF, Vaidya A. Biomarkers to Guide Medical Therapy in Primary Aldosteronism. Endocrine Reviews. 2023;(August):1–26.

55. Brown JM, Siddiqui M, Calhoun DA, Carey RM, Hopkins PN, Williams GH, Vaidya A. The unrecognized prevalence of primary aldosteronism a cross-sectional study. Annals of Internal Medicine. 2020;173(1):10–20.

56. Hsu C-Y, Saver JL, Ovbiagele B, Wu Y-L, Cheng C-Y, Lee M. Association Between Magnitude of Differential Blood Pressure Reduction and Secondary Stroke Prevention: A Meta-analysis and Meta-Regression. JAMA Neurology. 2023;80(5):506–515.

57. Grenet G, Le HH, Bejan-Angoulvant T, Erpeldinger S, Boussageon R, Kassaï B, Moulin P, Gueyffier F, Cucherat M. Association between difference in blood pressure reduction and risk of cardiovascular events in a type 2 diabetes population: A meta-regression analysis. Diabetes & Metabolism. 2019;45(6):550–556.

58. Fralick M, Colacci M, Odutayo A, Siemieniuk R, Glynn RJ. Lowering of hemoglobin A1C and risk of cardiovascular outcomes and all-cause mortality, a meta-regression analysis. Journal of Diabetes and its Complications. 2020;34(11):107704.

59. Wang N, Fulcher J, Abeysuriya N, Park L, Kumar S, Tanna GLD, Wilcox I, Keech A, Rodgers A, Lal S. Intensive LDL cholesterol-lowering treatment beyond current recommendations for the prevention of major vascular events: a systematic review and meta-analysis of randomised trials including 327 037 participants. The Lancet Diabetes & Endocrinology. 2020;8(1):36–49.

60. Sakima A, Yamazato M, Kohagura K, Ishida A, Matayoshi T, Tana T, Nakamura Y, Ohya Y. Achievement rate of target blood pressure in patients with hypertension treated by hypertension specialists and non-specialists in a real-world setting. Hypertension Research. 2023;46(11):2460–2469.

61. Ettehad D, Emdin CA, Kiran A, Anderson SG, Callender T, Emberson J, Chalmers J, Rodgers A, Rahimi K. Blood pressure lowering for prevention of cardiovascular disease and death: a systematic review and meta-analysis. The Lancet. 2016;387(10022):957–967.

