## Supplemental Data for "MAP3D, a patient-centered, quantitative, generalizable outcome measure for describing outcomes with primary aldosteronism therapies"

**Supplemental Table 1: Surgical Outcomes by PASO Biochemical classification**

| **Outcome** | **Complete Biochemical,**  **N=38** | **Partial Biochemical, n=24** | **p-value** |
| --- | --- | --- | --- |
| Age, y | 56 (11) | 59 (11) | 0.27 |
| Time to last clinic follow up, days | 223 (105-345) | 171 (107-345) | 0.68 |
| SBP, mmHg | 125 (10) | 124 (11) | 0.89 |
| DBP, mmHg | 81 (9) | 80 (7) | 0.59 |
| Time to biochemical measure post op, days | 87 (37-233) | 73 (48-142) | 0.76 |
| K, mmol/L | 4.4 (4.2-4.6) | 4.3 (4.1-4.5) | 0.18 |
| eGFR, ml/min | 75 (22) | 74 (14) | 0.90 |
| Aldosterone, pmol/L | 262 (200-359) | 211 (151-323) | 0.18 |
| Renin, mIU/L | 20 (13-34) | 3.9 (3.3-5.1) | **<0.0001** |
| ARR, pmol/mIU | 12 (7-23) | 59 (34-120) | **<0.0001** |
| ΣDDD | 0 (0-0.67) | 0.88 (0-1.3) | 0.02 |
| Final MAP3D | 101 (88-158) | 141 (107-345) | 0.20 |
| Delta MAP3D | -267 (-165 to -410) | -350 (-149 to -421) | 0.49 |
| % change in MAP3D | -72% (-50 to - 78%) | -68% (-56 to -78%) | 0.62 |

SBP, systolic blood pressure, DBP, diastolic blood pressure, DDD, total defined daily doses, eGFR, estimated glomerular filtration rate, ARR, aldosterone-renin-ratio.

**Supplemental Table 2: Medical Outcomes by PAMO Biochemical classification**

| **Outcome** | **Complete Biochemical,**  **N=43** | **Partial Biochemical, n=12** | **Absent Biochemical,**  **N=8** | **p-value** |
| --- | --- | --- | --- | --- |
| Age, y, | 58 (10) | 62 (11) | 61 (12) | 0.47 |
| SBP, mmHg | 120 (117-125) | 126 (120-136) | 126 (119-133) | 0.34 |
| DBP, mmHg | 80 (75-83) | 83 (75-90) | 83 (75-90) | 0.45 |
| MAP, mmHg | 53 (50-55) | 55 (50-60) | 55 (50-60) | 0.88 |
| K, mmol/L | **4.3 (4.1-4.6)*** | 4.2 (4.0-4.8) | **3.6 (3.5-4.2)*** | **0.01** |
| eGFR, ml/min | 77 (63-86) | 77 (67-93) | 88 (64-94) | 0.18 |
| Renin, mIU/L | **19 (13-44)*^φ^** | **4.8 (4.1-6.6)*** | **2.9 (2.0-17)^φ^** | **<0.0001** |
| ΣDDD | 2.0 (1.3-3.5) | 2.0 (1.0-3.3) | 1.3 (0.7-4.0) | 0.69 |
| Median SP dose, mg | 50 (50-100) | 50 (50-75) | 50 (25-75) | 0.41 |
| Median MRA DDD | 1.0 (0.7-1.3) | 0.83 (0.7-1.3) | 0.7 (0.25-2.0) | 0.83 |
| Final MAP3D | 330 (161) | 303 (117) | 324 (197) | 0.87 |
| Delta MAP3D | -116(254) | -57 (128) | -79 (257) | 0.72 |
| % change in MAP3D | -9% (51%) | -11% (31%) | -9% (61%) | 0.98 |

SBP, systolic blood pressure, DBP, diastolic blood pressure, DDD, total defined daily doses, eGFR, estimated glomerular filtration rate. SP, spironolactone, MRA, mineralocorticoid receptor antagonist.

**Supplemental Table 3: Patient characteristics after adrenalectomy compared to medical therapy**

| **Characteristic**  **(all med, IQR)** | **Adrenalectomy, n=68** | **Medical Therapy, n=85** | **p-value** |
| --- | --- | --- | --- |
| Age, y, | 57 (11) | 57 (11) | 0.47 |
| SBP, mmHg | 125 (119-133) | 124 (118-132) | 0.56 |
| DBP, mmHg | 80 (75-87) | 80 (75-87) | 0.77 |
| MAP, mmHg | 96 (89-101) | 94 (90-100) | 0.71 |
| K, mmol/L | 4.3 (0.4) | 4.3 (0.4) | 0.09 |
| eGFR, ml/min | 74 (19) | 77 (18) | 0.24 |
| Renin, mIU/L | 10 (4-24) | 14 (6-30) | 0.15 |
| ΣDDD | **0 (0-1)** | **2.0 (1.1-3.5)** | **<0.0001** |
| Final MAP3D | **102 (92-193)** | **282 (195-436)** | **<0.0001** |
| Delta MAP3D | **-284 (-169 to -283)** | **-54 (+38 to -234)** | **<0.0001** |
| % change in MAP3D | **-71% (-56 to -79%)** | **-16% (-20% to +49%)** | **<0.0001** |

SBP, systolic blood pressure, DBP, diastolic blood pressure, DDD, total defined daily doses, eGFR, estimated glomerular filtration rate.

**Supplemental Figure 1A : PASO Surgical Outcome Scoring**

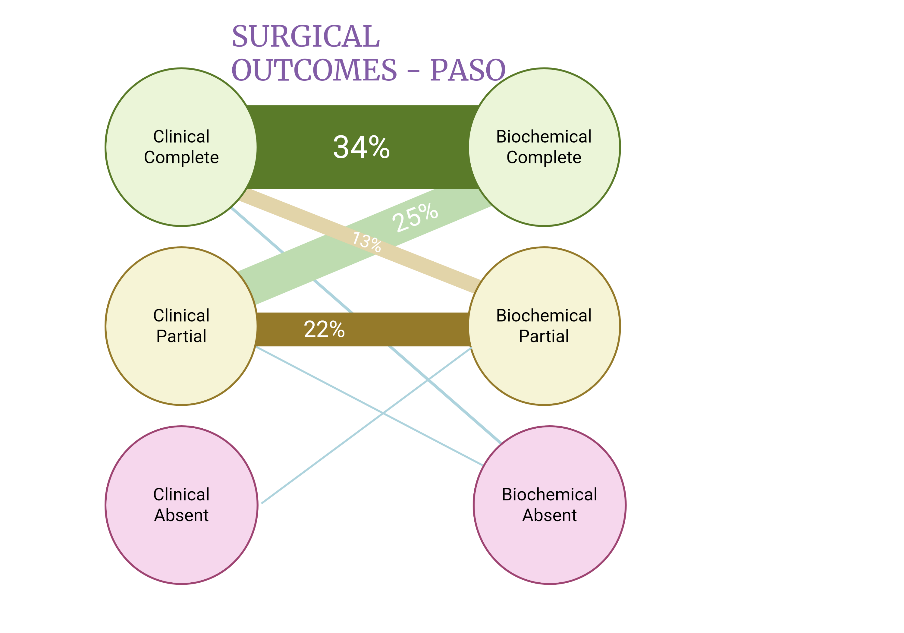
**Supplemental Figure 1B: PAMO Surgical Outcome Scoring**

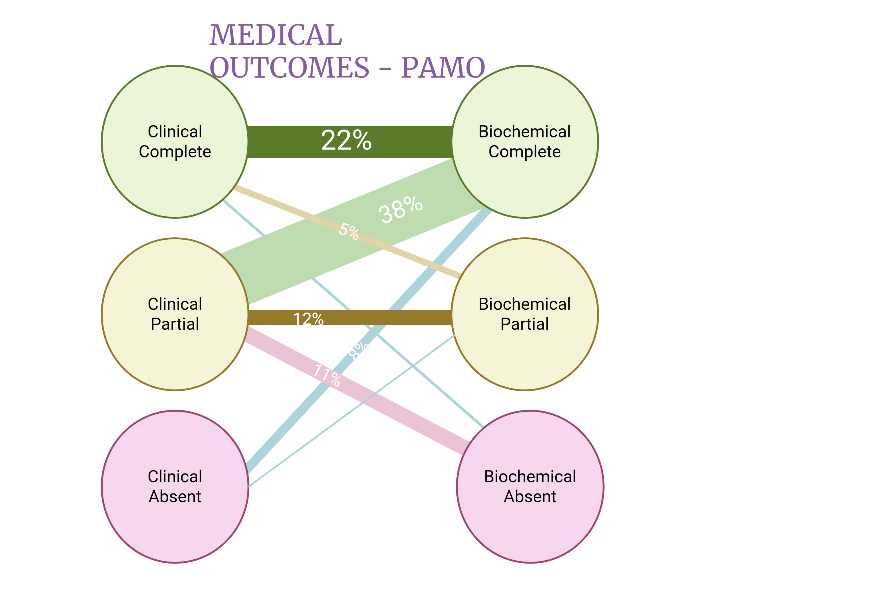
